# Readmissions after ‘Before Medically Advised’ Discharges from Hospitalization for COPD Exacerbation

**DOI:** 10.64898/2026.12.15.26370060

**Authors:** Kelsie M Mietla, Kevin J Psoter, Balasubramanian Aparna, Fawzy Ashraf, Putcha Nirupama, Robert A Wise, Nadia N Hansel, Meredith C McCormack, J Henry Brems

**Author notes:** **Corresponding Author Contact Information:** Name: J. Henry Brems.

## Abstract

Acute exacerbations of chronic obstructive pulmonary disease (AE-COPD) exacerbations are one of the most common causes of hospitalization in the U.S. Readmissions following AE-COPD strain healthcare systems and are associated with increased morbidity and mortality. Before medically advised (BMA) discharges, also known as discharge against medical advice, present a key challenge to providing optimal care for AE-COPD, and patients who discharge BMA after hospitalization for AE-COPD face both a severely higher risk of 30-day readmission and lower likelihood of receiving guideline-recommended medications. In this study, we sought to describe differences in readmission patterns including readmission diagnoses, outcomes, and subsequent outpatient care provided after AE-COPD between those discharging when medically advised versus those discharging BMA. We found that individuals discharging BMA from an admission for AE-COPD were more likely to be readmitted but had similar reasons for and severity of readmission compared to non-BMA discharges. We also found that individuals discharging BMA had lower rates of maintenance inhaler prescription on their initial BMA discharge that were then increased after readmission. These findings highlight an important and addressable gap in COPD care.

## Introduction

Acute exacerbations of chronic obstructive pulmonary disease (AE-COPD) exacerbations are one of the most common causes of hospitalization in the U.S.^1^ Readmissions following AE-COPD strain healthcare systems and are associated with increased morbidity and mortality.^1–3^ Before medically advised (BMA) discharges, also known as discharge against medical advice, present a key challenge to providing optimal care for AE-COPD,^4^ and patients who discharge BMA after hospitalization for AE-COPD face both a severely higher risk of 30-day readmission and lower likelihood of receiving guideline-recommended medications.^5,6^ Despite the challenges faced by this population, little else is known about their care or outcomes, which may help to inform the development of future interventions.

In this study, we sought to describe differences in readmission patterns including readmission diagnoses, outcomes, and subsequent outpatient care provided after AE-COPD between those discharging when medically advised versus those discharging BMA.

## Methods

We conducted a retrospective cohort study using electronic health record data from five hospitals within the Johns Hopkins Health System of patients aged 40 years or older who were admitted for AE-COPD between January 2016 and December 2025. We identified AE-COPD admissions using an admission International Classification of Diseases, 10^th^ Revision (ICD-10) code of J44.1, which has been previously validated for this cohort.^7^ We included admissions in which the patient received at least one dose of systemic steroids. Admissions resulting in a discharge to another acute care hospital or to hospice care were excluded. All admissions were classified as BMA or non-BMA (discharging when medically advised) according to their discharge disposition code. Each admission is referred to as an ‘index admission’ to distinguish it from a potential corresponding readmission, defined as an admission to the hospital within 30 days of discharge from the index admission. Thus, multiple index admissions per individual could be included.

Among all index admissions, we assessed both all-cause and respiratory-specific readmission within 30 days of discharge. Readmissions were classified as respiratory-specific if an admission diagnosis ICD-10 code for the readmission was classified as such according to Clinical Classifications Software Refined (CCSR).^8^ For non-respiratory-specific readmissions, we further evaluated the proportion with a cardiovascular-specific ICD-10 code.

Among those readmitted within 30 days, we assessed the following for the readmission hospitalization: (i) discharge disposition (ii) length of stay, (iii) admission to the intensive care unit (ICU), (iv) use of non-invasive ventilation (NIV) or high-flow nasal canula (HFNC), and (v) use of invasive mechanical ventilation.

Additional outcomes included provision of a prescription for oral corticosteroids and maintenance inhalers (long-acting muscarinic antagonist [LAMA], long-acting beta agonist [LABA], inhaled corticosteroids [ICS], all of which were assessed both at discharge from the index admission and discharge from the readmission.

Baseline demographics of study participants at time of each individual’s first admission were summarized and compared between those discharging BMA and non-BMA. Crude outcomes were summarized and compared between individuals discharging BMA and non-BMA using unadjusted logistic regression, and negative binomial regression, as appropriate. Multivariable models included adjustment for age, sex, race, length of stay, exacerbation in prior year, discharge disposition from index admission, insurance, medical center, time of discharge, use of NIV or HFNC, and Charlson Comorbidity Index. All models utilized robust standard errors to account for multiple admissions for individuals. Lastly, outpatient medication prescriptions at discharge were compared between groups for both the initial admission and readmission.

This study was approved by the Johns Hopkins School of Medicine Institutional Review Board (Identifier: IRB00543070) as minimal risk with a waiver of informed consent.

## Results

A total of 18,195 admissions for AE-COPD among 9,830 unique individuals were included, of which, 540 (3.0%) resulted in BMA discharge with 416 individuals experiencing at least one BMA discharge. At time of first admission, a greater proportion of those discharged BMA had a hospitalization for AE-COPD in the previous 12 months compared to those discharged non-BMA, but a similar proportion required NIV or HFNC or required invasive mechanical ventilation (Table 1).

**Table 1.** Characteristics by Individual at Initial Admission.

|  | **Non-BMA<br>(N=9,414)** | **BMA<br>(N=416)** | **P value** |
|---|---|---|---|
| **Age (yrs), mean(SD)** | 70.3 (11.7) | 60.7 (8.9) | <0.001 |
| **Female, n(%)** | 3,180 (33.8%) | 127 (30.5%) | 0.17 |
| **Race, n(%)** |  |  | <0.001 |
| White | 3,397 (36.1%) | 183 (44.0%) |  |
| Black | 1,654 (17.6%) | 96 (23.1%) |  |
| Am. Indian | 20 (0.2%) | 2 (0.5%) |  |
| Asian | 110 (1.2%) | 4 (1.0%) |  |
| Other/Unknown | 4,233 (45.0%) | 131 (31.5%) |  |
| **Housing instability, n(%)** | 101 (1.1%) | 15 (3.6%) | <0.001 |
| **ADI, median(IQR)\*** | 38.0 (16.0-66.0) | 62.0 (36.0-83.0) | <0.001 |
| **Insurance, n(%)** |  |  | <0.001 |
| Private | 850 (9.0%) | 37 (8.9%) |  |
| Medicare | 2,445 (26.0%) | 78 (18.8%) |  |
| Medicaid | 690 (7.3%) | 68 (16.3%) |  |
| Self-pay/Uninsured | 132 (1.4%) | 5 (1.2%) |  |
| **Employment, n(%)** |  |  | <0.001 |
| Disabled | 793 (8.4%) | 91 (21.9%) |  |
| Employed | 388 (4.1%) | 19 (4.6%) |  |
| Not employed | 936 (9.9%) | 96 (23.1%) |  |
| Retired | 3,184 (33.8%) | 80 (19.2%) |  |
| **AE-COPD ED visit or admission in past 12 months, n(%)** | 110 (2.6%) | 39 (20.2%) | <0.001 |
| **Prescription prior to exacerbation, n(%)** |  |  |  |
| LABA | 2,733 (29.0%) | 164 (39.4%) | <0.001 |
| LAMA | 2,060 (21.9%) | 144 (34.6%) | <0.001 |
| ICS | 2,766 (29.4%) | 171 (41.1%) | <0.001 |
| **History of CHF, n(%)** | 1,435 (15.2%) | 101 (24.3%) | <0.001 |
| **History of substance use disorder, n(%)** | 523 (5.6%) | 66 (15.9%) | <0.001 |
| **Charlson Comorbidity Index, median(IQR)** | 5 (5-6) | 5 (4-7) | 0.07 |
| **BiPAP or HFNC, n(%)** | 1,144 (12.2%) | 54 (13.0%) | 0.61 |
| **Mechanical ventilation, n(%)** | 694 (7.4%) | 27 (6.5%) | 0.50 |
| **Admission to ICU, n(%)** | 425 (10.0%) | 19 (9.8%) | 0.93 |

\*Data missing for 2,080 non-BMA and 63 BMA admissions

Among all index admissions, those discharging BMA were more likely to experience both all-cause (25% vs 17%, p<0.001) and respiratory-specific (16% vs 11%, p<0.001) readmission within 30-days. Results were similar in adjusted analyses. Kaplan-Meier plots of the time to readmission are presented in Figure 1.

**Figure 1.**
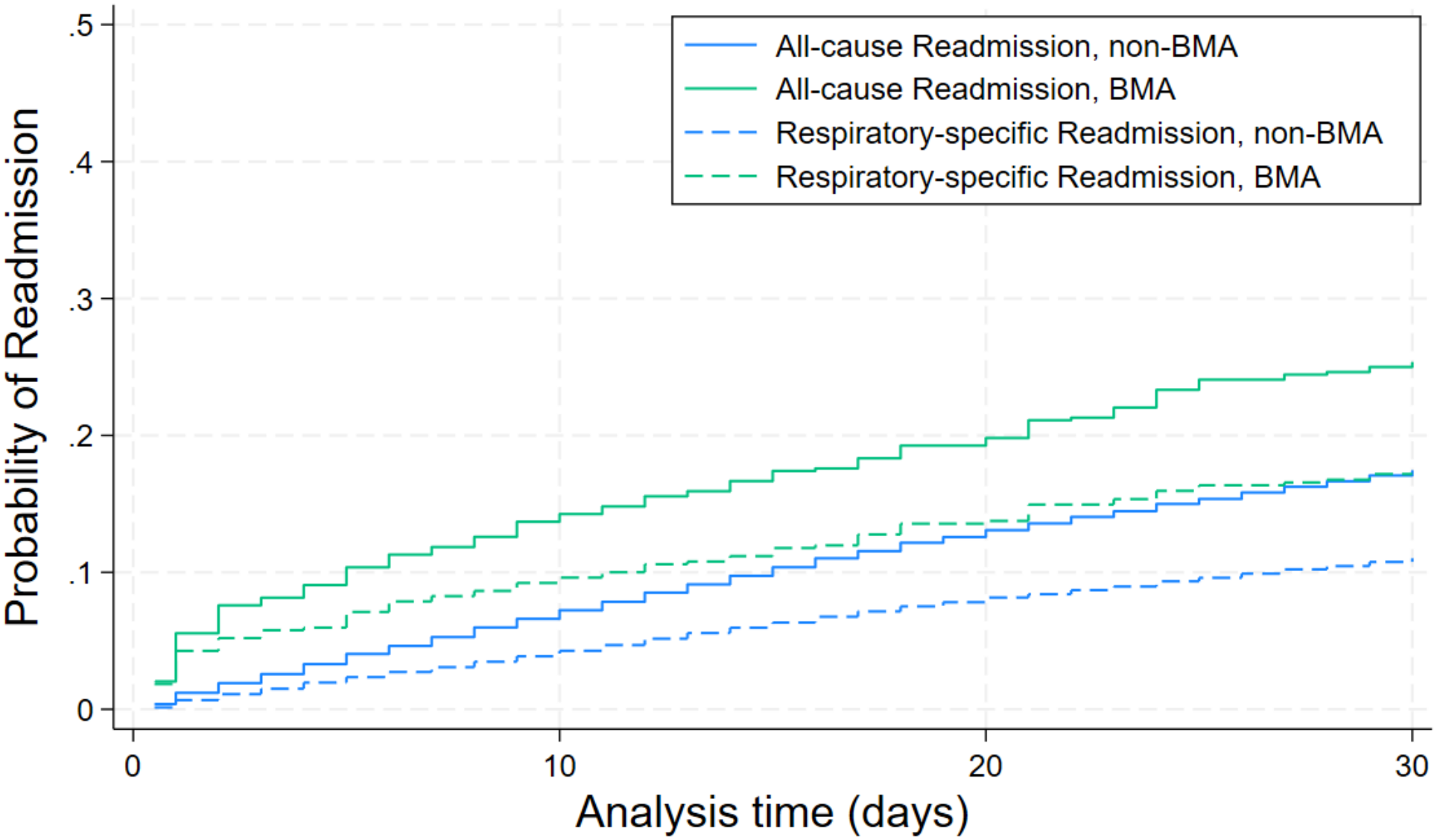
Probability of All-Cause and Respiratory-Specific Readmissions Between BMA and Non-BMA Admissions. Kaplan-Meier curves demonstrate the probability of all-cause (solid) and respiratory-specific (dashed) readmission among those discharging non-BMA (blue or BMA (green) from admission for AE-COPD.

We identified a total of 3,220 all-cause 30-day readmissions, of which 137 (4.3%) occurred after BMA discharge. Among those readmitted, a similar proportion were respiratory-specific among those discharging BMA versus non-BMA from the index admission (65% vs 61%, p=0.41). Among the 1,254 non-respiratory-specific readmissions, a similar proportion of those discharging BMA and non-BMA from the index admission had a cardiovascular-specific diagnosis associated with their readmission (33% vs 40%, p=0.32).

Discharge disposition from the readmission is displayed in Figure 2. Among all readmissions, those who had discharged BMA were more likely to discharge BMA again from the readmission (28% vs 2%, p<0.001) compared to those with a non-BMA discharge.

**Figure 2.**
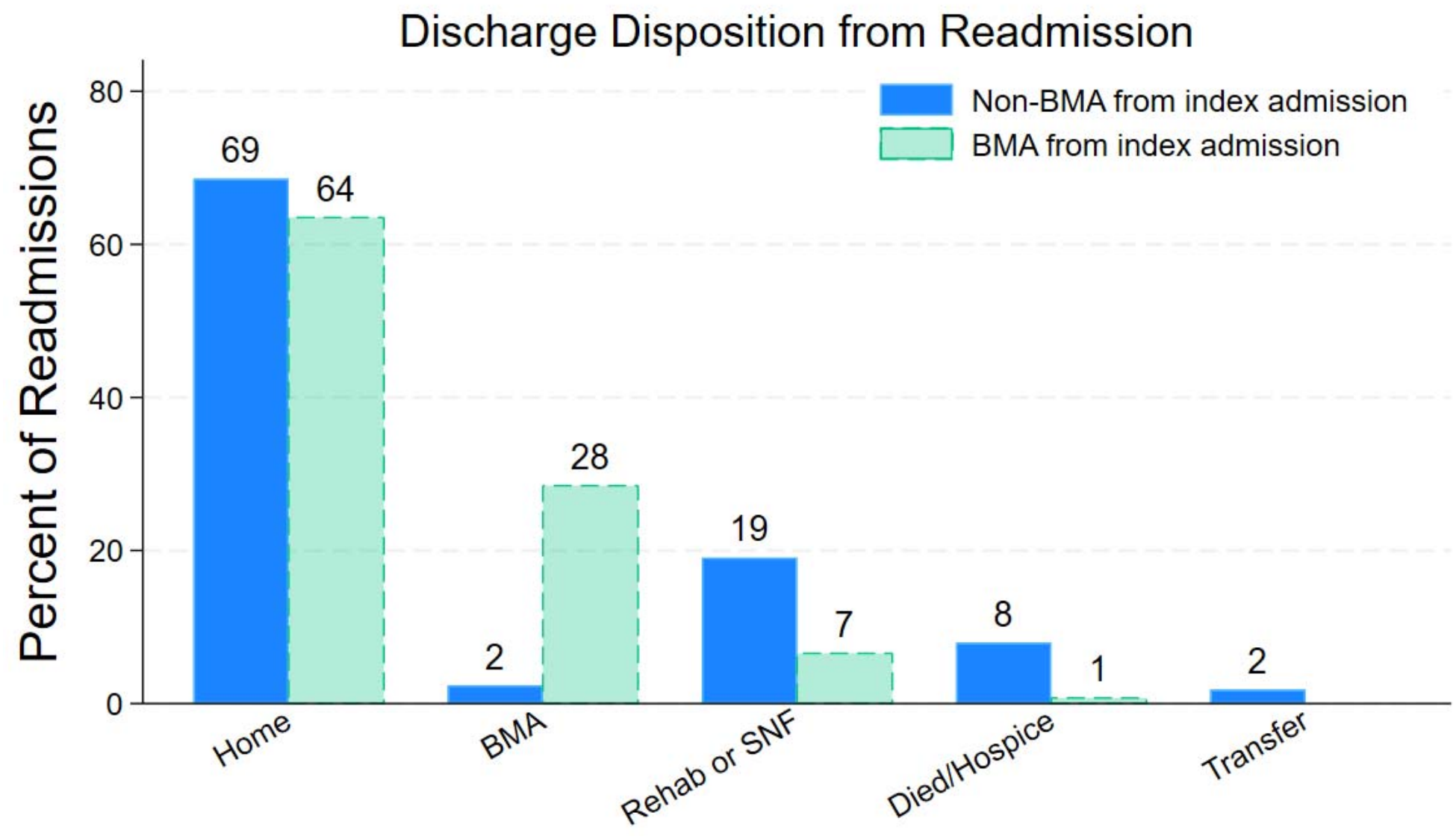
Discharge Disposition from Readmission. The proportion of individuals with each discharge disposition from their readmission are shown. Results are stratified according to whether the patient initial AE-COPD admission that preceded the readmission was a non-BMA (blue) or BMA (green) discharge.

Those who had discharged BMA, compared to non-BMA discharges, had a shorter median length of stay (4 vs 5 days, p<0.001) of the readmission, but a similar proportion required NIV or HFNC (34% vs 31%, p=0.60), invasive mechanical ventilation (8% vs 8%, p=0.91), and ICU care (15% vs 16%, p=0.75) during the readmission. In adjusted analyses, there was no statistically significant difference in length of stay between BMA vs non-BMA discharge, and comparisons of all other outcomes remained qualitatively unchanged.

While those discharging BMA were less likely to receive prescriptions for oral steroids (45% vs 63%, p<0.001) or maintenance inhalers (32% vs 49%, p<0.001) at time of discharge from index admission, they were more likely to receive maintenance inhaler prescriptions when discharging from their readmission (42% vs 30%, p=0.003) (Figure 3).

**Figure 3.**
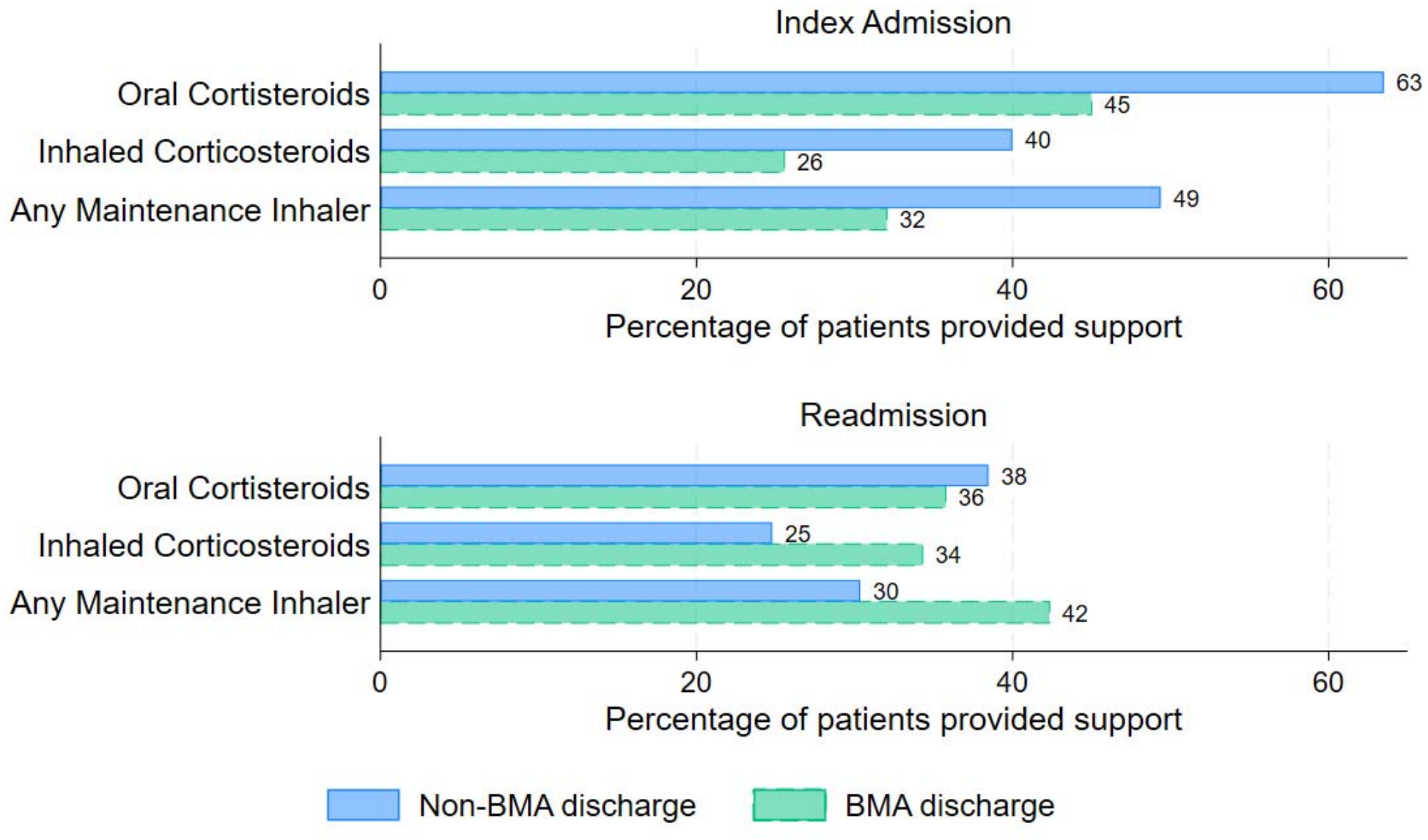
Medications Prescribed at Discharge from Admission and Readmission. The proportion of admissions and readmissions for which each patient was provided an outpatient prescription for each medication are shown and stratified according to whether the initial AE-COPD admission resulted in a non-BMA (blue) or BMA (green) discharge. Results are shown separately for prescriptions provided at time of discharge from the initial AE-COPD admission (top) or from the readmission (bottom).

## Discussion

In this retrospective cohort study of admissions for AE-COPD, we found that individuals discharging BMA were more likely to be readmitted within 30-days, but readmission diagnoses and severity of illness at readmission were generally similar. Individuals discharging BMA from the index admission for AE-COPD were far more likely to discharge BMA again from the readmission. They were also less likely to be prescribed maintenance inhalers from the index admission but more likely to be prescribed maintenance inhalers on readmission. These findings may have important potential implications for strategies to improve care among this population.

Our results provide some context as to why patients who discharge BMA may be at greater risk of readmission. Despite the fact that those discharging BMA initially may have had incomplete treatment of their AE-COPD at their index admission, a similar proportion of readmissions were due to respiratory-specific diagnoses regardless of BMA status. While this point may reflect the issue of multi-morbidity among patients with COPD,^9–11^ it also suggests that the excess burden of readmissions among those discharging BMA may not be driven by incomplete inpatient care. Instead, differences social stressors, comorbidities, and outpatient care may contribute to this risk.

The identified gaps in prescribing steroids and inhalers may be especially important for this population. Because patients who discharged BMA were less likely to receive a maintenance inhaler prescription at their index admission but were more likely to receive one after their readmission, our findings may suggest clinicians are identifying and addressing a gap in their outpatient care only at time of readmission. Moreover, this point aligns with prior studies that suggested patients do indeed remain interested in care after BMA discharge, despite sometimes common misconceptions.^12,13^ Finally, because patients who discharge BMA initially were more likely to do so again and because they face greater socioeconomic barriers to care,^14,15^ clinicians should potentially consider arranging outpatient medications and follow-up early in the admission for patients at-risk of discharging BMA.^16^ However, more data remains necessary to guide optimal care for patients who discharge BMA.

Several limitations should be considered when interpreting these results. First, use of ICD-10 coding may have resulted in misclassification of both index exacerbations and causes of readmissions. However, we used validated schema and would not expect differential bias by group. Second, because we utilized electronic health record data from a single health system, system-level variation in BMA discharges may limit generalizability. ^17^ Third, we only captured readmissions within our health system and thus could have underestimated the frequency of readmission. Further research is needed to understand the observed differences in post-discharge care and to develop strategies to reduce readmission for patients discharging BMA after admission for COPD exacerbation.

In conclusion, we found that individuals discharging BMA from an admission for AE-COPD were more likely to be readmitted but had similar reasons for and severity of readmission compared to non-BMA discharges. The lower rates of maintenance inhaler prescription after initial BMA discharge that were then increased after readmission highlight an important and addressable gap in COPD care.

## Data Availability

All data produced in the present work are contained in the manuscript

## List of Abbreviations

AE-COPD: acute exacerbation of chronic obstructive pulmonary disease
BMA: before medically advised; ICD-10=International Classification of Diseases, 10^th^ Revision
CCSR: Clinical Classifications Software Refined
ICU: intensive care unit
NIV: non-invasive ventilation
HFNC: high-flow nasal canula
LAMA: long-acting muscarinic antagonist
LABA: long-acting beta agonist
ICS: inhaled corticosteroid
IQR: interquartile range

## Acknowledgments

KMM, KJP, AB, AF, NP, RAW, NNH, MCM, and JHB were responsible for the conception of this work. KMM, JHB, and KJP were responsible for data analysis and interpretation. KMM and JHB were responsible for manuscript drafting. KJP, AB, AF, NP, RAW, NNH, and MCM were responsible for critical manuscript review. All authors gave final approval of the manuscript prior to submission.

